# Interpretable machine learning to predict functional difficulty among children aged 5–17 years in Bangladesh: Evidence from the Multiple Indicator Cluster Survey 2025

**DOI:** 10.64898/2026.12.28.26371639

**Authors:** Md. Rakib Akon, Md. Moyazzem Hossain

## Abstract

Functional difficulty, a limitation in basic activities such as seeing, walking, learning, communicating or managing emotions, affects about one in ten children worldwide, and most affected children live in low- and middle-income countries, including Bangladesh. These children are less likely to attend school and more likely to have poor mental health, yet little is known about which children in Bangladesh are most at risk. This study aimed to predict functional difficulty among children aged 5 to 17 years in Bangladesh using interpretable machine learning (ML) and to identify its key predictors. We analyzed data on 36,709 children extracted from the Bangladesh Multiple Indicator Cluster Survey 2025. Three binary outcomes were predicted, namely physical and sensory, cognitive and emotional, and overall functional difficulty. Predictors were selected with the Boruta algorithm, and ten ML algorithms were trained on 80% of the data. For each outcome, the model with the highest cross-validated area under the receiver operating characteristic curve (AUC) was selected, and all models were evaluated on the remaining 20%. SHapley Additive exPlanations (SHAP) were used to interpret the selected models. The weighted prevalence was 2.3% for physical and sensory, 4.2% for cognitive and emotional and 5.7% for overall functional difficulty. Gradient boosting achieved AUCs of 0.849 (95% confidence interval 0.811 to 0.884) for physical and sensory and 0.751 (0.707 to 0.790) for cognitive and emotional difficulty, and CatBoost achieved 0.744 (0.706 to 0.778) for overall functional difficulty. The child’s education, early childhood education, caregiver depression and anxiety, and division were the strongest predictors, and natural hazards and solid cooking fuel also contributed to cognitive and emotional difficulty. Interpretable ML applied to routine survey data can identify children at higher risk of functional difficulty. School-based screening and support for caregiver mental health could help to reduce this burden in Bangladesh.

## Introduction

Childhood disability is a major global public health concern. Almost 240 million children, about one in ten, live with a disability, and these children are 49% more likely never to have attended school than other children [1]. They are also about twice as likely to experience violence [2]. Because disability arises from the interaction between health conditions and environmental barriers, surveys now measure functional difficulty in basic activities such as seeing, walking, learning or controlling behavior, rather than diagnosed conditions [3]. The child functioning module, developed by the United Nations Children’s Fund (UNICEF) and the Washington Group on Disability Statistics, measures 13 such domains among children aged 5 to 17 years and is part of the Multiple Indicator Cluster Surveys (MICS) [3,4]. Early identification of children at risk is central to the Sustainable Development Goal commitment to inclusive education. The burden falls mainly on low- and middle-income countries (LMICs). South Asia alone is home to 64 million children with moderate to severe disability, about 27% of the global total [5]. Across LMICs, functional difficulty is more common among children from poorer households and among those whose mothers have little or no education [6,7], and children with functional difficulty in 44 LMICs were more than twice as likely as other children to show daily signs of anxiety and depression [8]. In South Asia, children with disabilities in Nepal were less likely to attend school [9], and in Punjab, Pakistan, severe physical discipline was associated with cognitive and emotional difficulty [10].

In Bangladesh, the MICS 2025 found functional difficulty in 5.7% of children aged 5 to 17 years, with a more than threefold difference between divisions [11], and 60% of children with disabilities in this age group were out of education in 2021 [12]. The Rights and Protection of Persons with Disabilities Act 2013 commits the country to identifying and supporting these children [13], but this requires evidence on which children are most at risk. Studies of the MICS 2019 linked child functional difficulty with demographic factors [14–16]. Caregiver mental health, cooking fuel and natural hazards have received little attention, although maternal depression is common in Bangladesh [17] and solid fuel use and floods have been linked to poorer development and mental health among children and adolescents [18,19]. These studies also analyzed the overall indicator only, although the emotional items of the module behave differently from its physical and cognitive items [20,21], and they used conventional regression, which may miss non-linear relationships and interactions among predictors.

Machine learning (ML) can capture such complex relationships and has been used increasingly with national survey data in Bangladesh, for example to predict early childhood development, learning difficulty, low birth weight and antenatal care use [22–25]. SHapley Additive exPlanations (SHAP) make these models interpretable by showing how much each predictor contributes to a prediction and in which direction [26]. However, evidence on the use of ML to predict child functional difficulty in Bangladesh remains limited. This study therefore aimed to predict physical and sensory, cognitive and emotional, and overall functional difficulty among children aged 5 to 17 years in Bangladesh using interpretable ML, and to identify the key predictors of each outcome.

## Materials and methods

### Data source and sample

This study used data extracted from the Bangladesh MICS 2025, a nationally representative household survey conducted by the Bangladesh Bureau of Statistics with financial and technical support from UNICEF [11]. The survey used a two-stage stratified cluster design, in which 3,149 clusters were selected with probability proportional to size and 20 households were selected systematically in each cluster. Of 61,470 occupied households, 61,207 (99.6%) were interviewed. One child aged 5 to 17 years was selected at random in each household, and interviews were completed for 36,709 of 37,671 eligible children (97.4%), all of whom were included in this analysis (S1 Fig).

### Data collection

Data came from three survey questionnaires [11]. The household questionnaire recorded the age and sex of household members, assets, cooking fuel and experience of natural hazards (flood, drought, cyclone or landslide). The questionnaire for children aged 5 to 17 years was answered by the mother or primary caregiver and covered the child’s age, schooling, early childhood education (ECE) and the child functioning module. The questionnaire for women aged 15 to 49 years recorded education and children ever born and, for women aged 18 to 49 years, functioning with the Washington Group Short Set and how often they felt anxious or depressed [27]. Trained female interviewers collected the data face to face on tablets between 24 February and 30 June 2025, with daily supervision and re-interviews for quality control. Each child’s record was linked to the household and caregiver records.

### Outcome variables

The caregiver rated each domain of the child functioning module from no difficulty to cannot do at all, and for anxiety and depression reported how often the child seemed very anxious or very sad, from daily to never [4]. Following the MICS 2025 report, the two communication items were combined, giving 13 domains. A child had difficulty in a domain when the caregiver reported a lot of difficulty or cannot do at all, or daily anxiety or depression. Three binary outcomes were defined. Physical and sensory difficulty was difficulty in seeing, hearing, walking or self-care. Cognitive and emotional difficulty was difficulty in any of the other nine domains, namely communication, learning, remembering, concentrating, accepting change, controlling behavior, making friends, anxiety and depression. Overall functional difficulty, the MICS standard indicator, was difficulty in any of the 13 domains. The two domain-specific outcomes were not mutually exclusive, and each outcome was modelled separately.

### Predictor variables

Twenty candidate predictors, covering the child, the mother or caregiver, the household and place of residence, were chosen on the basis of previous studies [14,15] and their availability in the MICS 2025 (Table 1 and S1 Table).

**Table 1.**
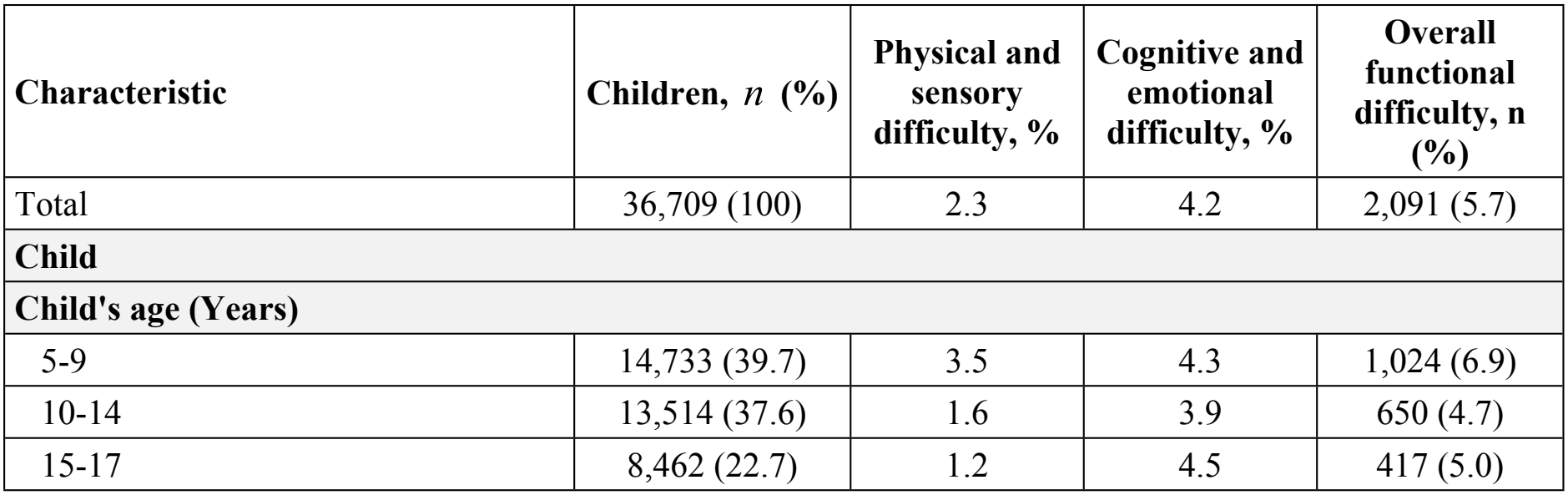
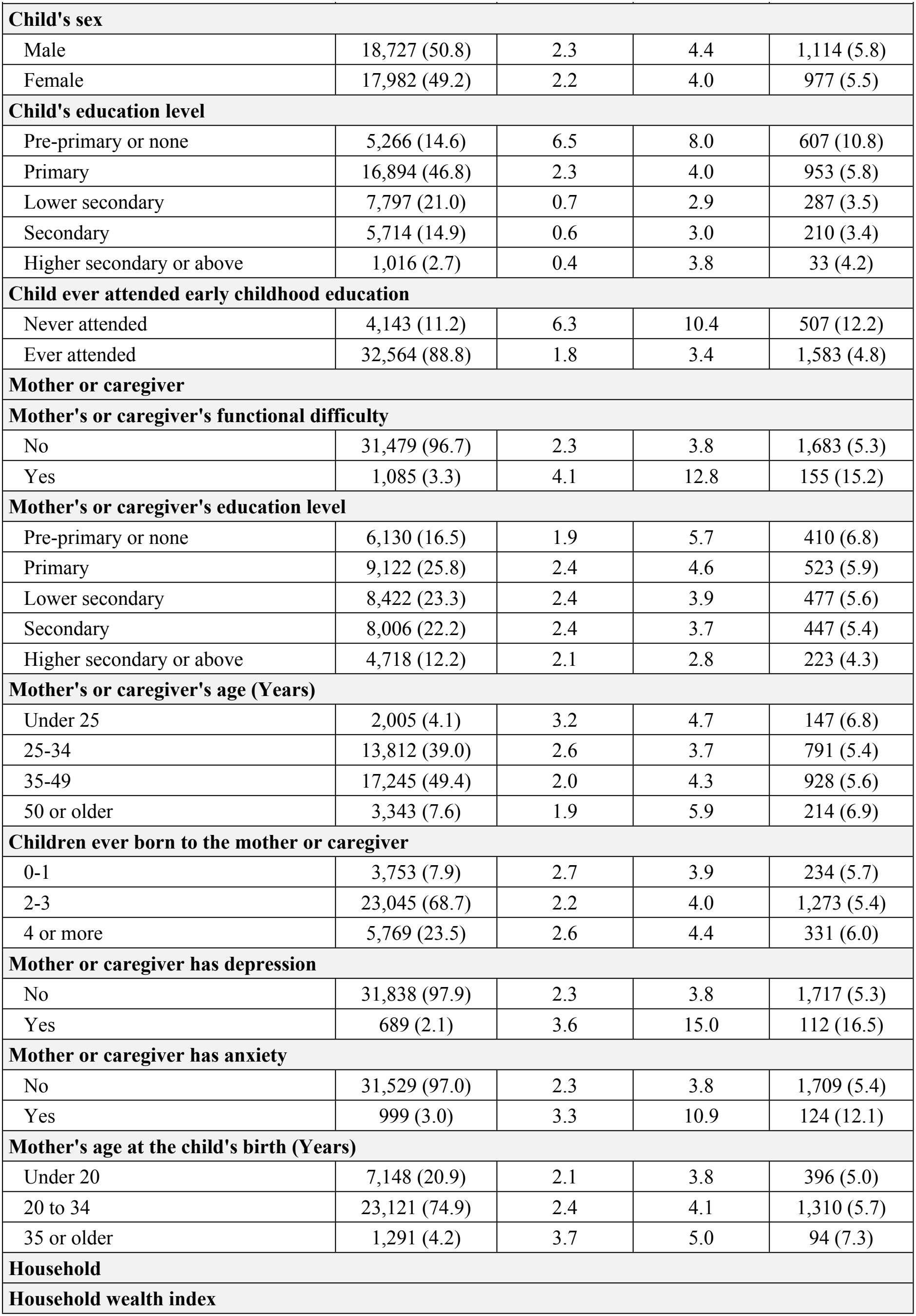
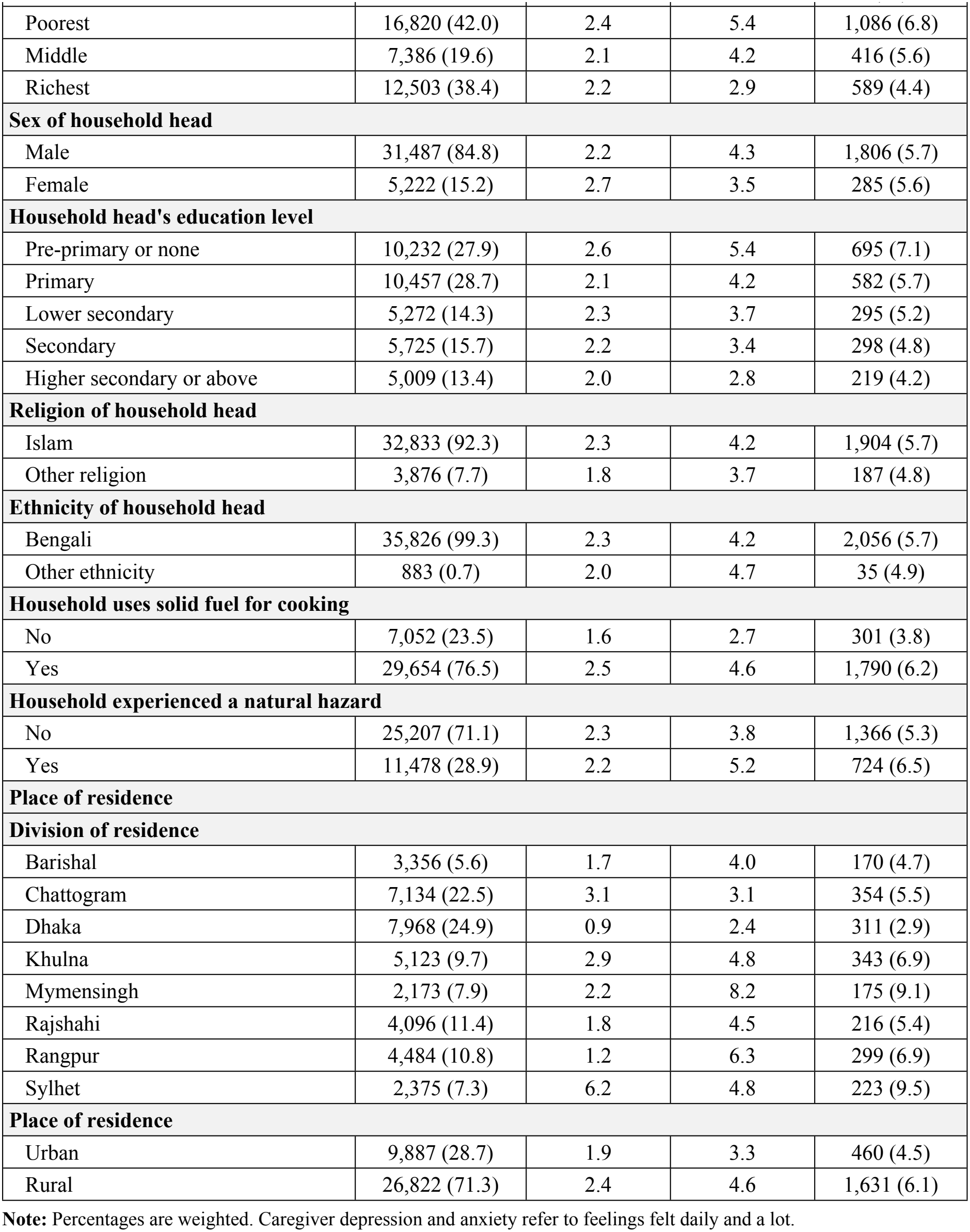
Characteristics of the children and prevalence of functional difficulty (*n* = 36,709)

### Data preprocessing and partition

Non-response and “don’t know” answers were treated as missing. The caregiver’s functional difficulty, depression, anxiety and children ever born came from the women’s questionnaire and were missing for 11.3% to 11.4% of children, mostly because caregivers who were male or older than 49 years were not interviewed. The mother’s age at the child’s birth was missing for 14.0%, and all other predictors for less than 1% (S1 Table). Missing values were imputed with the training-set median for continuous predictors and the most frequent category for categorical predictors. All variance inflation factors were below 4. The data were split once into a training set (80%, 29,369 children in 2,519 clusters) and a test set (20%, 7,340 children in 630 clusters), stratified by outcome. Children from the same cluster were kept in the same set, because splitting clusters can overstate performance [28]. The test set included 165, 316 and 417 children with physical and sensory, cognitive and emotional and overall functional difficulty, respectively, above the minimum of 100 events recommended for validating prediction models [29]. Feature selection, imputation and tuning used the training set only, and the workflow is shown in Fig 1.

**Fig 1.**
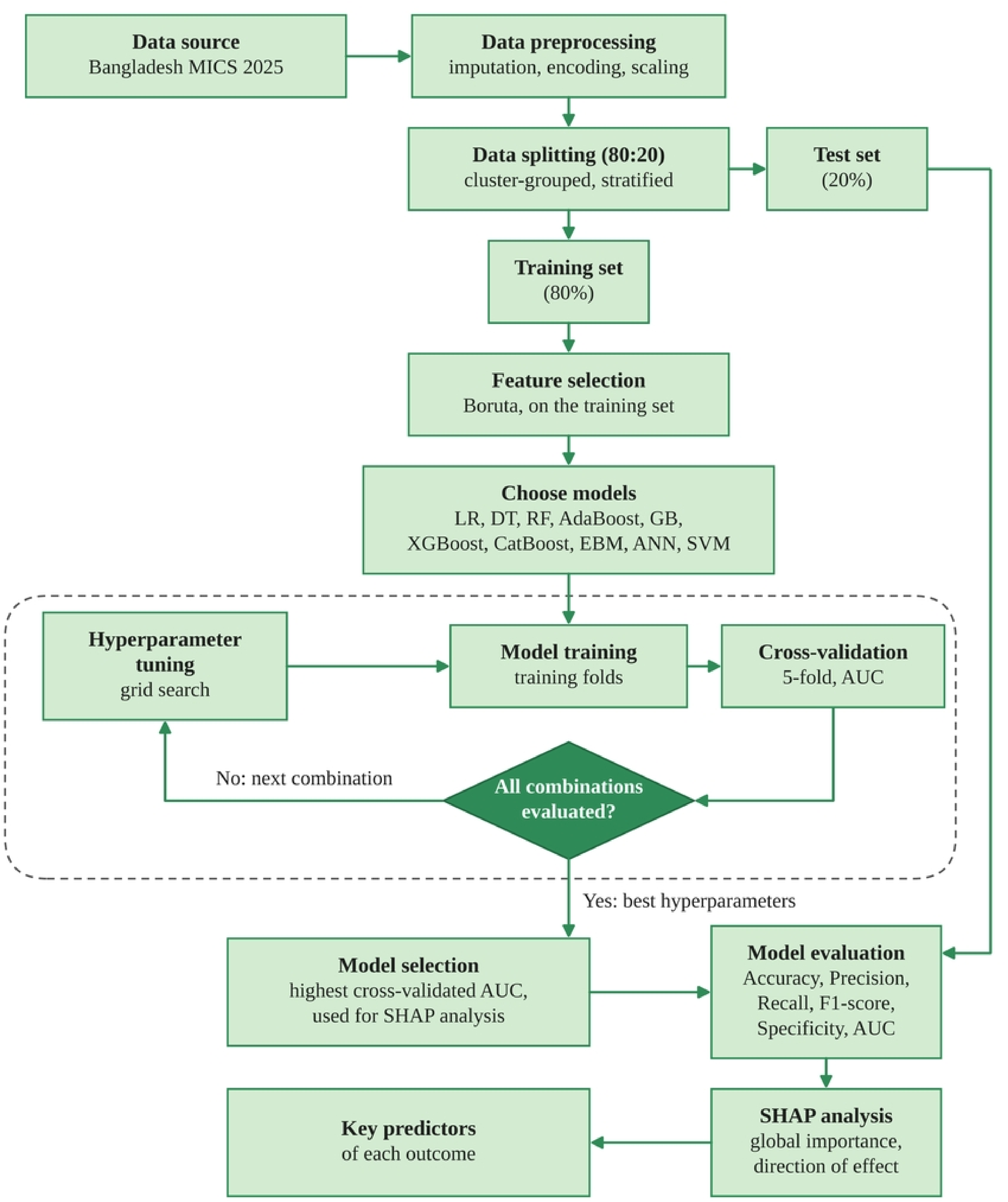
Machine learning workflow of the study. Note: MICS, Multiple Indicator Cluster Survey; LR, logistic regression; DT, decision tree; RF, random forest; AdaBoost, adaptive boosting; GB, gradient boosting; XGBoost, extreme gradient boosting; CatBoost, categorical boosting; EBM, explainable boosting machine; ANN, artificial neural network; SVM, support vector machine; AUC, area under the curve; SHAP, SHapley Additive exPlanations.

### Feature selection

Predictors were selected separately for each outcome in the training set with the Boruta algorithm [30]. Boruta compares the random forest importance of each predictor with that of randomly shuffled copies, called shadow features. A predictor was confirmed when its importance was consistently higher than the 60th percentile of the shadow importances (α = 0.05, up to 200 iterations), and only confirmed predictors were used.

### ML algorithms

Ten algorithms were compared, namely logistic regression (LR), decision tree (DT), random forest (RF) [31], adaptive boosting (AdaBoost) [32], gradient boosting (GB) [33], extreme gradient boosting (XGBoost) [34], categorical boosting (CatBoost) [35], explainable boosting machine (EBM) [36], artificial neural network (ANN) and support vector machine (SVM). They are described in S1 Appendix. For LR, ANN and SVM, categorical predictors were one-hot encoded and continuous predictors standardized.

### Class imbalance

Each outcome affected only 2% to 6% of children, which created class imbalance. Resampling was not used, because it distorts predicted probabilities without improving discrimination [37,38]. Instead, to address the class imbalance, the data split and cross-validation folds were stratified by outcome, all models except GB, EBM and ANN were trained with class weights inversely proportional to class frequency, and the classification threshold of each model was set to maximise the F1-score in the out-of-fold training predictions. Performance was judged mainly by the area under the receiver operating characteristic (ROC) curve (AUC), which is not affected by class imbalance. All models were trained with the MICS child sample weights, and a sensitivity analysis used resampling of the training set instead (S8 Table).

### Model training and selection

Hyperparameters were tuned in the training set by grid search with cluster-grouped, stratified 5-fold cross-validation, using the AUC as the criterion (S2 Table). The best combination was then refitted on the whole training set. For each outcome, the model with the highest mean cross-validated AUC was selected before the test set was used, because choosing among models on the test set would give an optimistic estimate of performance [39].

### Performance evaluation

All tuned models were applied once to the test set, and their predictions were summarized in a confusion matrix of true positives (TP), true negatives (TN), false positives (FP) and false negatives (FN). The accuracy measures can be defined as

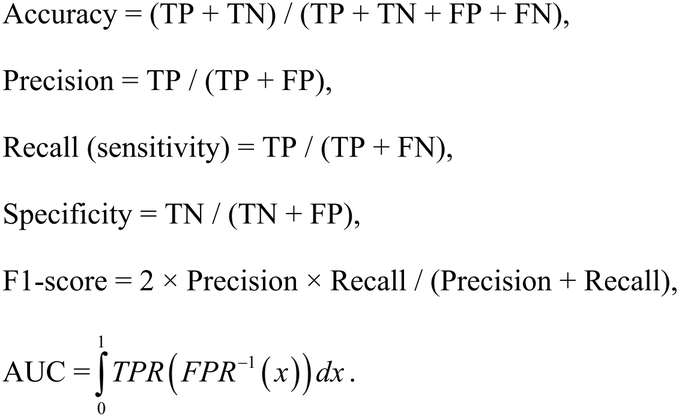

Accuracy is the proportion of all children classified correctly, precision the proportion of children predicted to have the outcome who had it, recall the proportion of children with the outcome who were identified and specificity the proportion of children without the outcome who were identified. The F1-score is the harmonic mean of precision and recall. Because few children had the outcome, accuracy mainly reflects the correct classification of children without it. Each model gives every child a predicted probability of the outcome, and a threshold turns this probability into a yes or no classification. The ROC curve plots the true positive rate (TPR), or sensitivity, against the false positive rate (FPR), or 1 -specificity, across all thresholds, showing how many affected children a model detects at the cost of false alarms. The AUC, the area under this curve, ranges from 0.5 (no better than chance) to 1.0 (perfect separation) and summarizes how well a model separates children with and without the outcome. Its 95% confidence interval (CI) was obtained from 1,000 bootstrap resamples of test-set clusters.

### Model interpretation

The selected model of each outcome was interpreted with SHAP, which is based on Shapley values from game theory [26]. SHAP divides each child’s prediction among the predictors, so that the predicted log odds of child *i* equal the average prediction of the model plus the SHAP values of all *M* predictors. The function is defined as

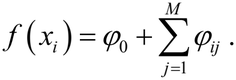

The SHAP value of predictor *j* is its average marginal contribution to the prediction over all subsets *S* of the other predictors in the full set *F* is defined as

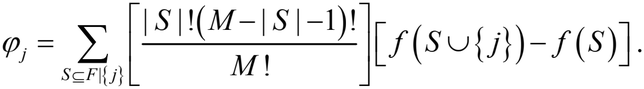

A positive SHAP value means that the predictor raised the child’s predicted risk, and a negative value that it lowered it. SHAP values were computed with TreeExplainer [40] for 2,500 randomly sampled test-set children. The mean absolute SHAP value gave the global importance of each predictor, and SHAP summary plots showed the direction of each association. Division entered the models as seven indicators, with Dhaka as the reference, and their SHAP values were summed into one value.

### Additional analyses

We also assessed calibration before and after logistic recalibration and decision curves (S6 Table and S2 Fig), performance by sex, age, residence and wealth (S7 Table), and sensitivity to the data split, predictor set, resampling, missing data, SHAP model and outcome definition (S8 Table). The training set exceeded the minimum sample size required for each model [41] (S1 Appendix).

### Software and ethics

Analyses used Python 3.13 with scikit-learn, XGBoost, CatBoost, InterpretML, BorutaPy and SHAP, and descriptive statistics were reproduced in R and Stata. Reporting followed the TRIPOD+AI (Transparent Reporting of a multivariable prediction model for Individual Prognosis Or Diagnosis, updated for artificial intelligence) statement [42] (S9 Table). The MICS 2025 protocol was approved by the Ethical Review Committee of International Centre for Diarrhoeal Disease Research, Bangladesh (icddr,b) (PR-24113), and informed consent was obtained from all respondents [11]. This study used anonymized data obtained from the UNICEF MICS program, and no further ethical approval was required.

## Results

### Characteristics and prevalence

Of the 36,709 children, 2,091 had overall functional difficulty, a weighted prevalence of 5.7%. Cognitive and emotional difficulty affected 4.2% of children and physical and sensory difficulty 2.3%. Among children with any difficulty, 60.0% had only cognitive or emotional difficulty, 26.0% only physical or sensory difficulty and 14.0% both. The most common domains were walking (1.6%), depression (1.5%), anxiety (1.4%), remembering (1.3%) and learning (1.2%) (S3 Table).

Prevalence differed by child, caregiver, household and regional characteristics (Table 1). Physical and sensory difficulty fell from 3.5% at 5 to 9 years to 1.2% at 15 to 17 years, whereas cognitive and emotional difficulty varied little with age. Overall functional difficulty reached 10.8% among children with pre-primary or no education and 12.2% among those who had never attended ECE, compared with 4.8% among those who had. Cognitive and emotional difficulty affected 15.0% of children whose caregiver had depression and 10.9% of those whose caregiver had anxiety, compared with 3.8% otherwise. Overall functional difficulty was also more common in the poorest than the richest households (6.8% and 4.4%), in households using solid cooking fuel (6.2% and 3.8%) and in rural areas (6.1% and 4.5%), and by division it ranged from 2.9% in Dhaka to 9.1% in Mymensingh and 9.5% in Sylhet, where physical and sensory difficulty was highest (6.2%).

### Selected predictors

Boruta confirmed 12 of the 20 predictors for physical and sensory difficulty and 16 each for cognitive and emotional difficulty and overall functional difficulty (Fig 2). Twelve predictors, including the child’s education and ECE, caregiver depression and anxiety and division, were confirmed for all three outcomes. Solid cooking fuel, natural hazards and the mother’s age at the child’s birth were confirmed only for cognitive and emotional and overall functional difficulty, and the sex, religion and ethnicity of the household head were rejected for every outcome.

**Fig 2.**
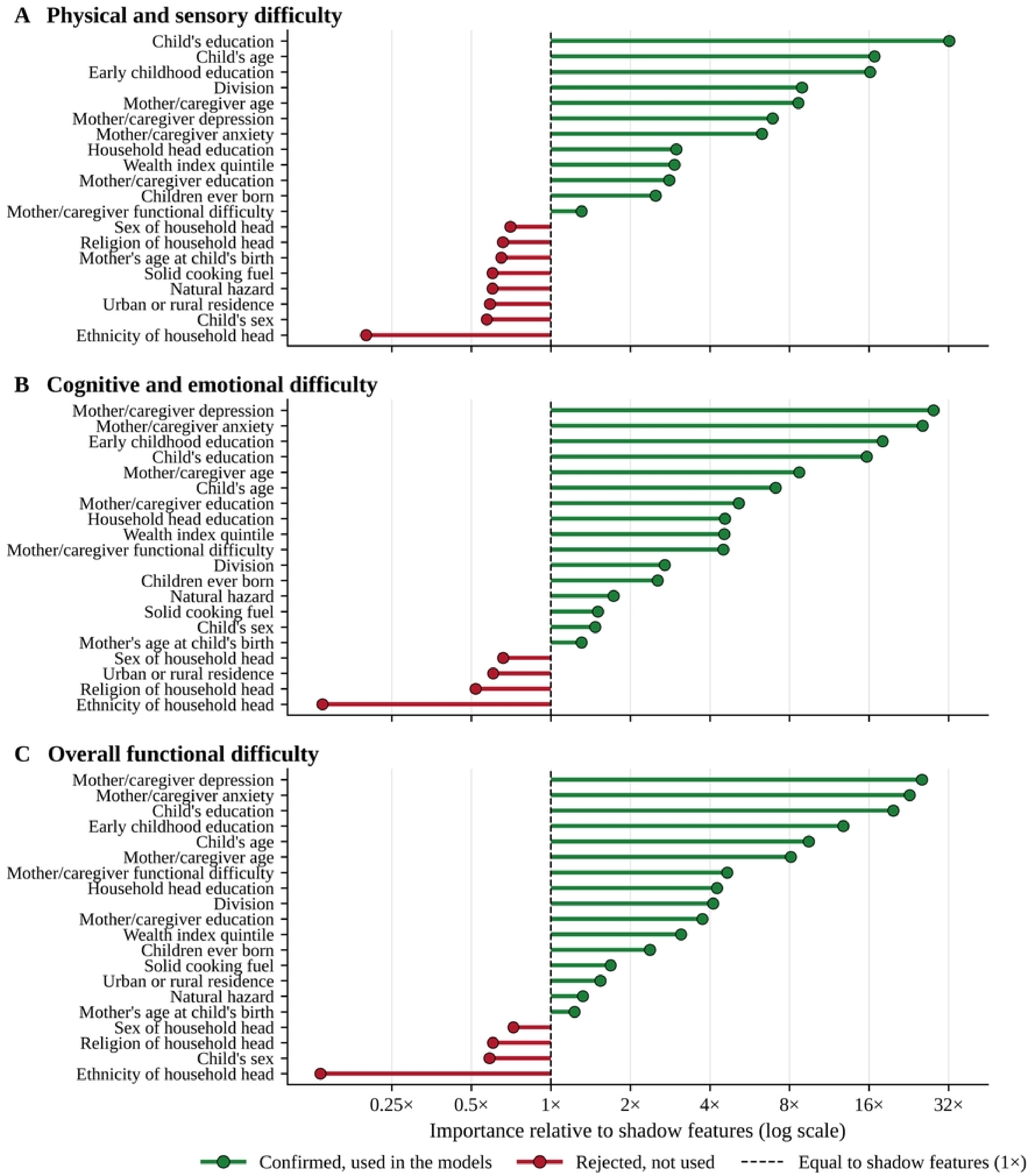
Boruta feature selection for the three outcomes. Note: Points show the median importance of each predictor relative to the shadow features in the training set (log scale). Green, confirmed and used in the models. Red, rejected.

### Model performance

In cross-validation, GB had the highest AUC for physical and sensory (0.793) and cognitive and emotional difficulty (0.741), and CatBoost for overall functional difficulty (0.727), so these models were selected (S5 Table). In the test set, GB correctly identified 21.2% of children with physical and sensory difficulty and 24.1% with cognitive and emotional difficulty, and CatBoost 30.9% with overall functional difficulty. The three models also correctly identified 98.7%, 97.3% and 93.4% of children without these outcomes (Fig 3). Accuracy, precision and F1-scores of all models are given in S4 Table. LR identified more children with physical and sensory difficulty (35.2%) but with lower precision (13.1%) and more false positives (385 compared with 96).

**Fig 3.**
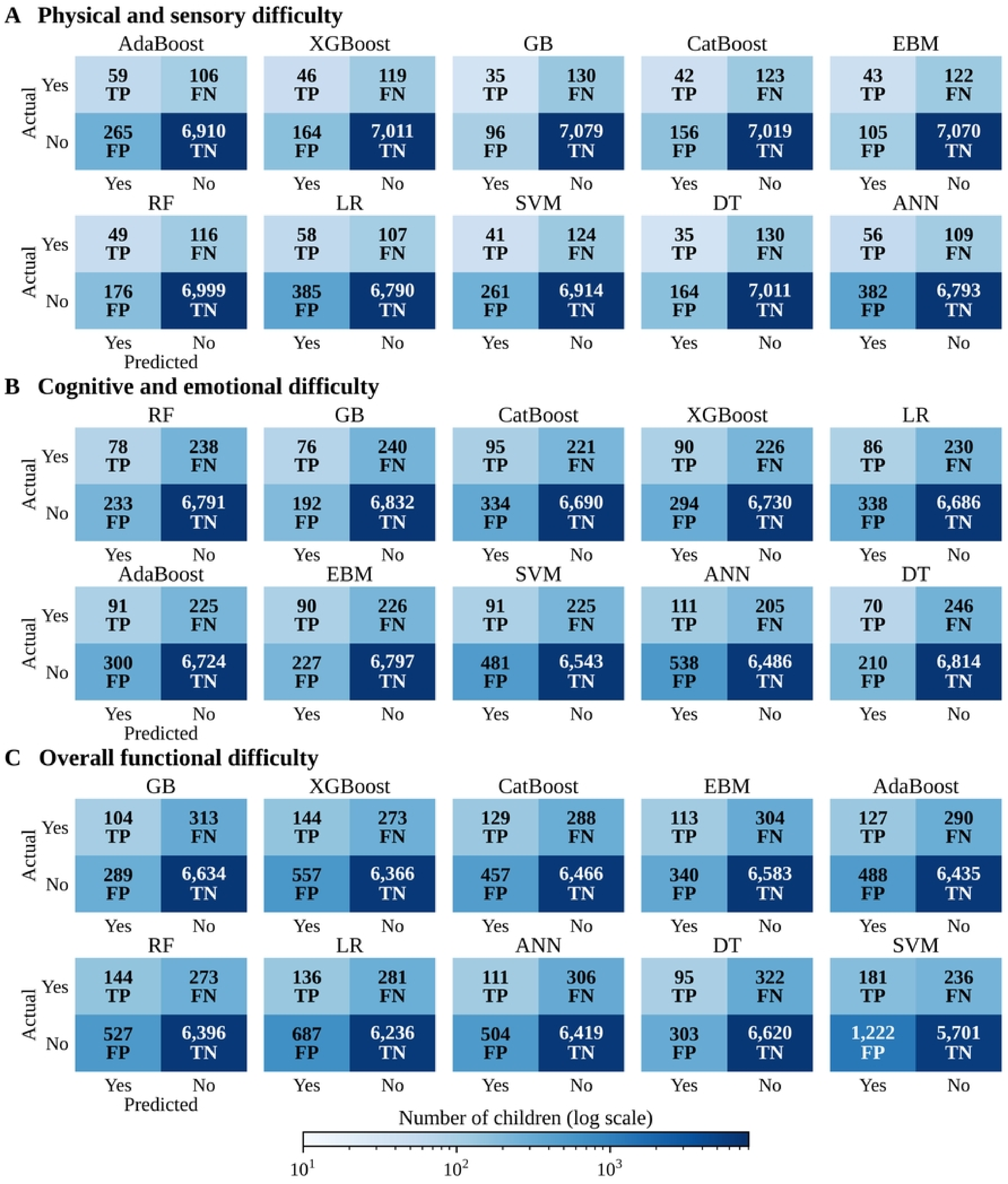
Confusion matrices of the ten models in the test set. Note: Models are ordered by AUC. TP, true positive; FN, false negative; FP, false positive; TN, true negative; AUC, area under the receiver operating characteristic curve. Model abbreviations are given in Fig 1.

For physical and sensory difficulty, GB achieved a test-set AUC of 0.849 (95% CI 0.811 to 0.884) and an accuracy of 96.8% (Fig 4). For cognitive and emotional difficulty, GB achieved an AUC of 0.751 (95% CI 0.707 to 0.790) and an accuracy of 94.1% (Fig 5), and for overall functional difficulty, CatBoost achieved an AUC of 0.744 (95% CI 0.706 to 0.778) and an accuracy of 90.2% (Fig 6). Discrimination was clearly higher for physical and sensory difficulty, where the AUCs of the ten models ranged from 0.783 to 0.854 and all five boosting models had a significantly higher AUC than LR (0.823) (S6 Table). For cognitive and emotional difficulty and overall functional difficulty, the AUCs were closer together (0.706 to 0.751). For every outcome, the model selected by cross-validation was within 0.006 of the highest test-set AUC, and DT, ANN and SVM had the lowest AUCs.

**Fig 4.**
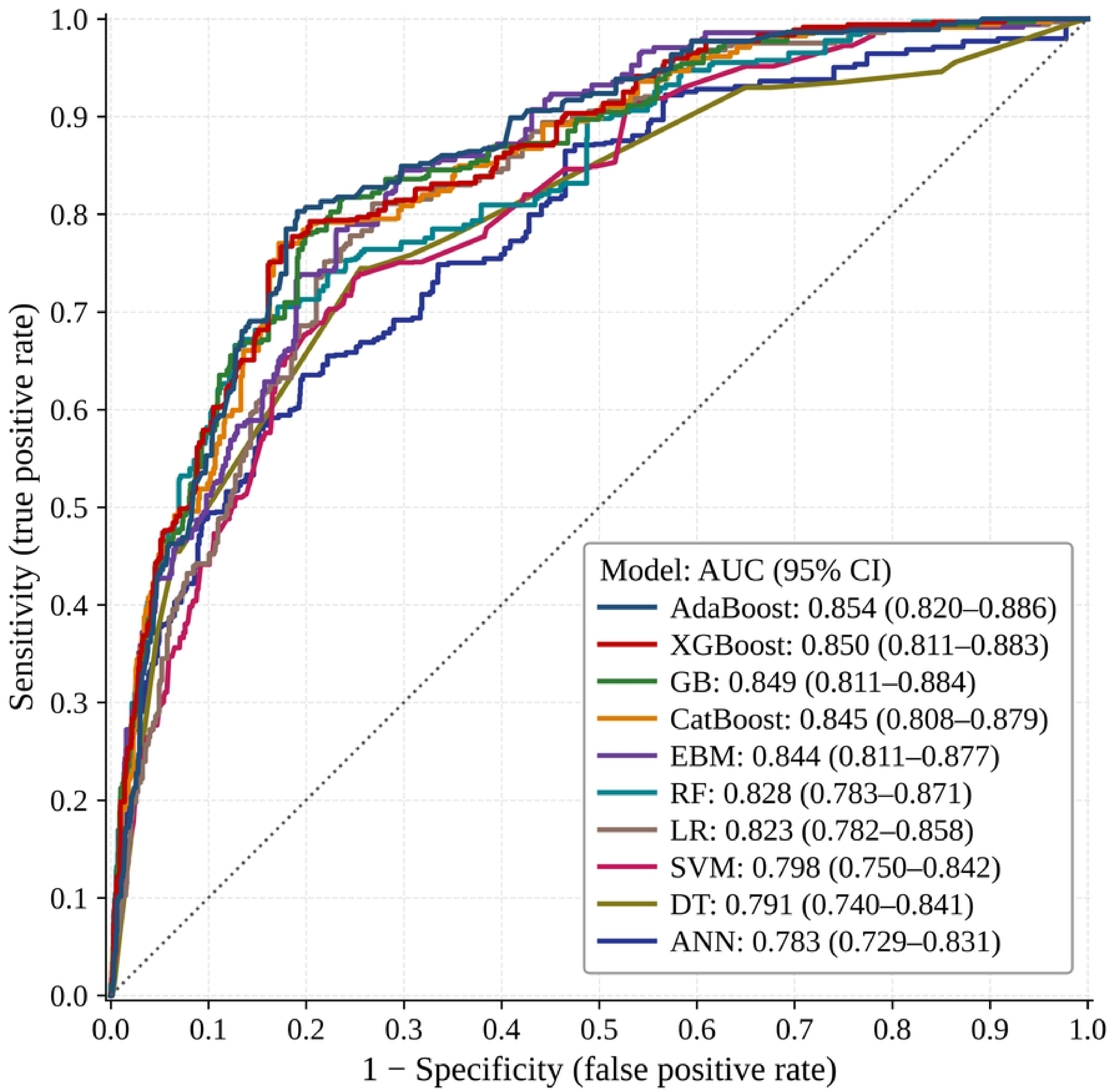
Receiver operating characteristic curves for physical and sensory difficulty in the test set. Note: The legend gives each model’s AUC with its 95% CI. AUC, area under the curve. CI, confidence interval. Model abbreviations are given in Fig 1.

**Fig 5.**
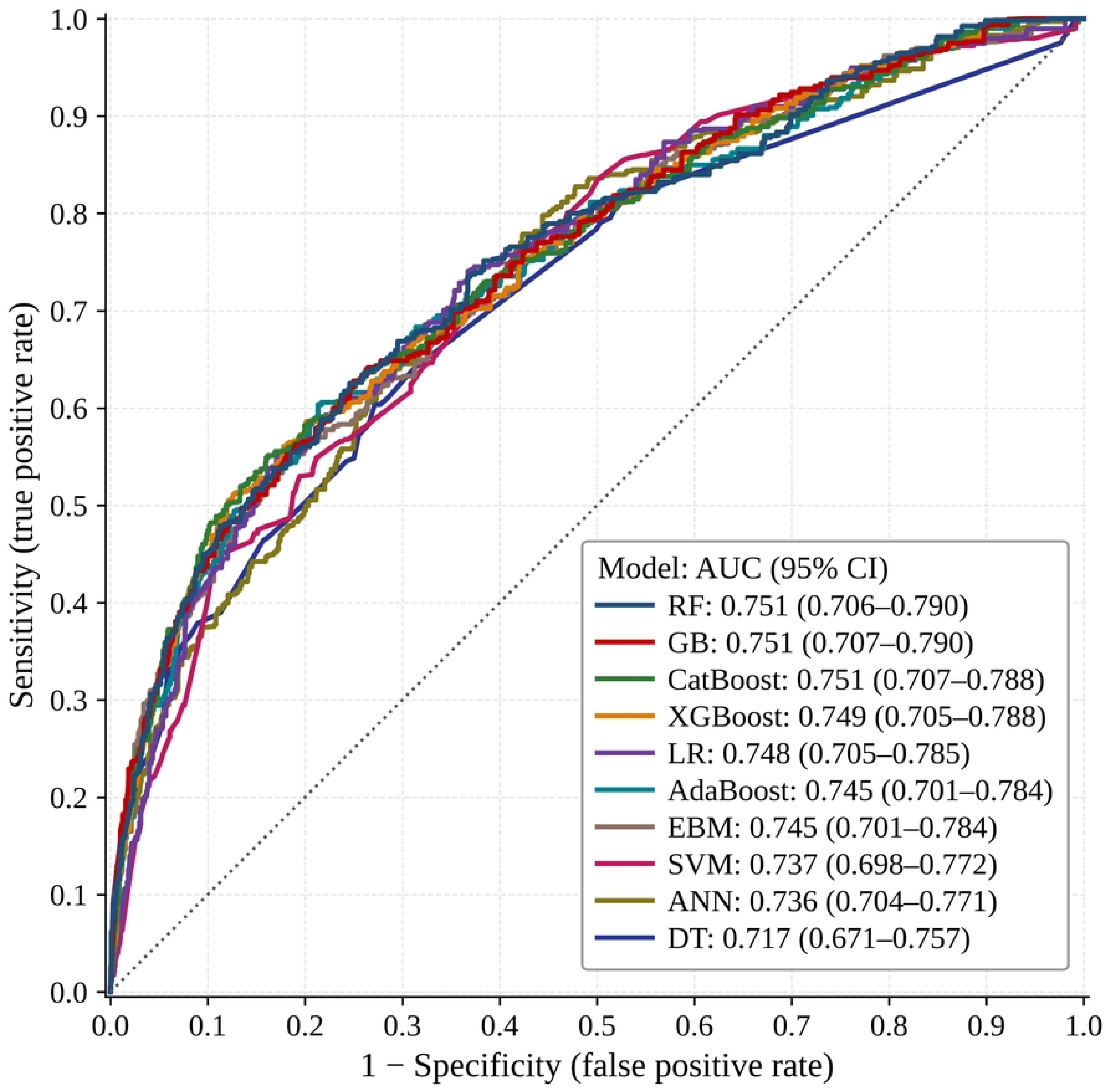
Receiver operating characteristic curves for cognitive and emotional difficulty in the test set.

**Fig 6.**
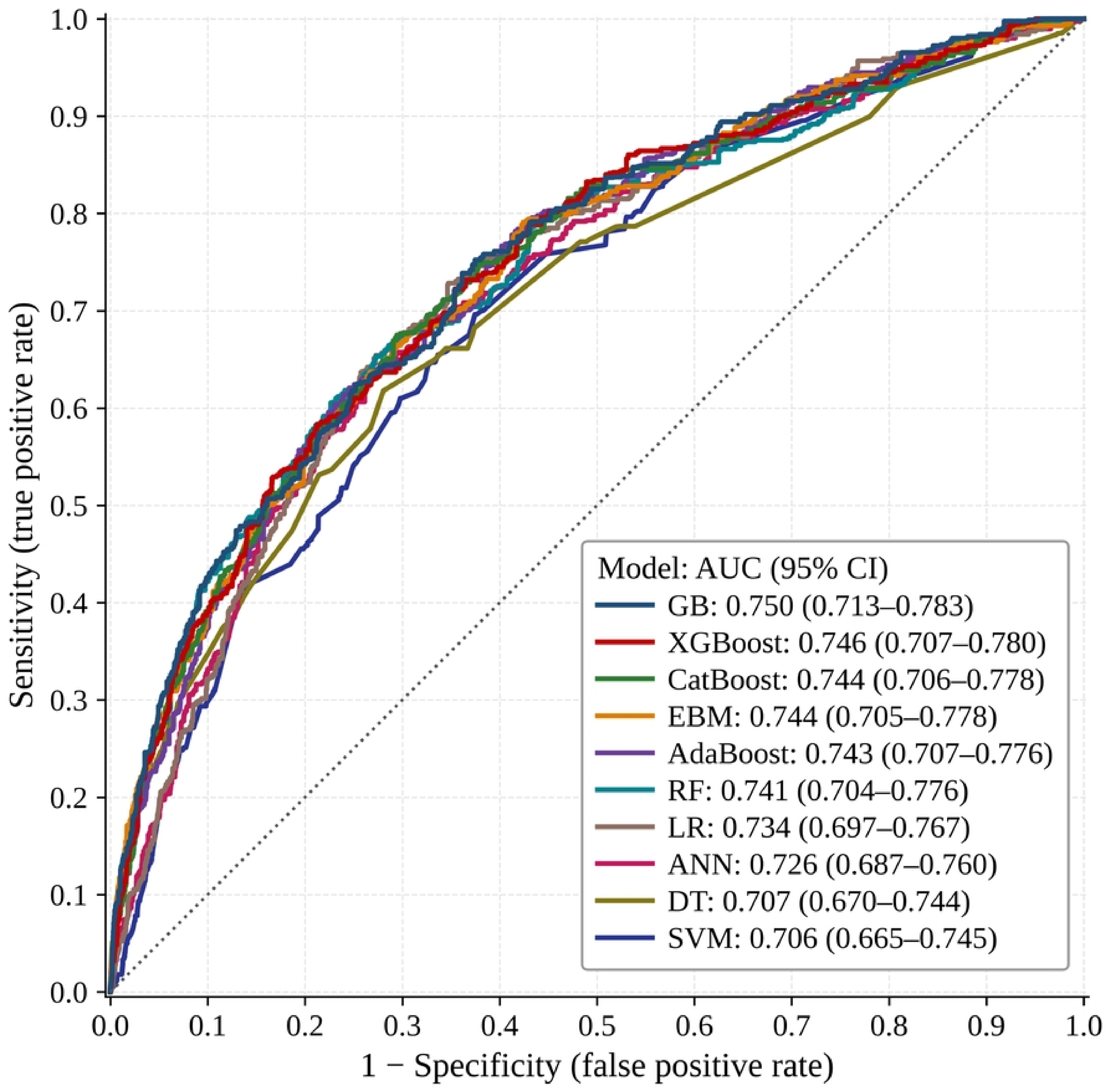
Receiver operating characteristic curves for overall functional difficulty in the test set.

### Key predictors

Fig 7 shows how each predictor contributed to the predictions of GB and CatBoost. For physical and sensory difficulty, the child’s education level (mean absolute SHAP value 0.29), division (0.26), the child’s age (0.23), caregiver anxiety (0.20) and ECE (0.10) were the five most influential predictors. Lower schooling, younger age, never attending ECE, more frequent caregiver anxiety and residence in a division with a higher prevalence increased the predicted risk. For cognitive and emotional difficulty, caregiver depression ranked first (0.23), followed by the child’s education level (0.18), caregiver anxiety (0.15), ECE (0.15) and division (0.14). More frequent caregiver depression and anxiety, lower schooling, never attending ECE, older age, natural hazards (eighth) and solid cooking fuel (thirteenth) increased the predicted risk. For overall functional difficulty, the child’s education level (0.30), caregiver anxiety (0.24), caregiver depression (0.22), division (0.16) and ECE (0.12) were the five most influential predictors, and solid cooking fuel ranked seventh. The caregiver’s own functional difficulty contributed little on average but strongly for the few children whose caregiver was affected.

**Fig 7.**
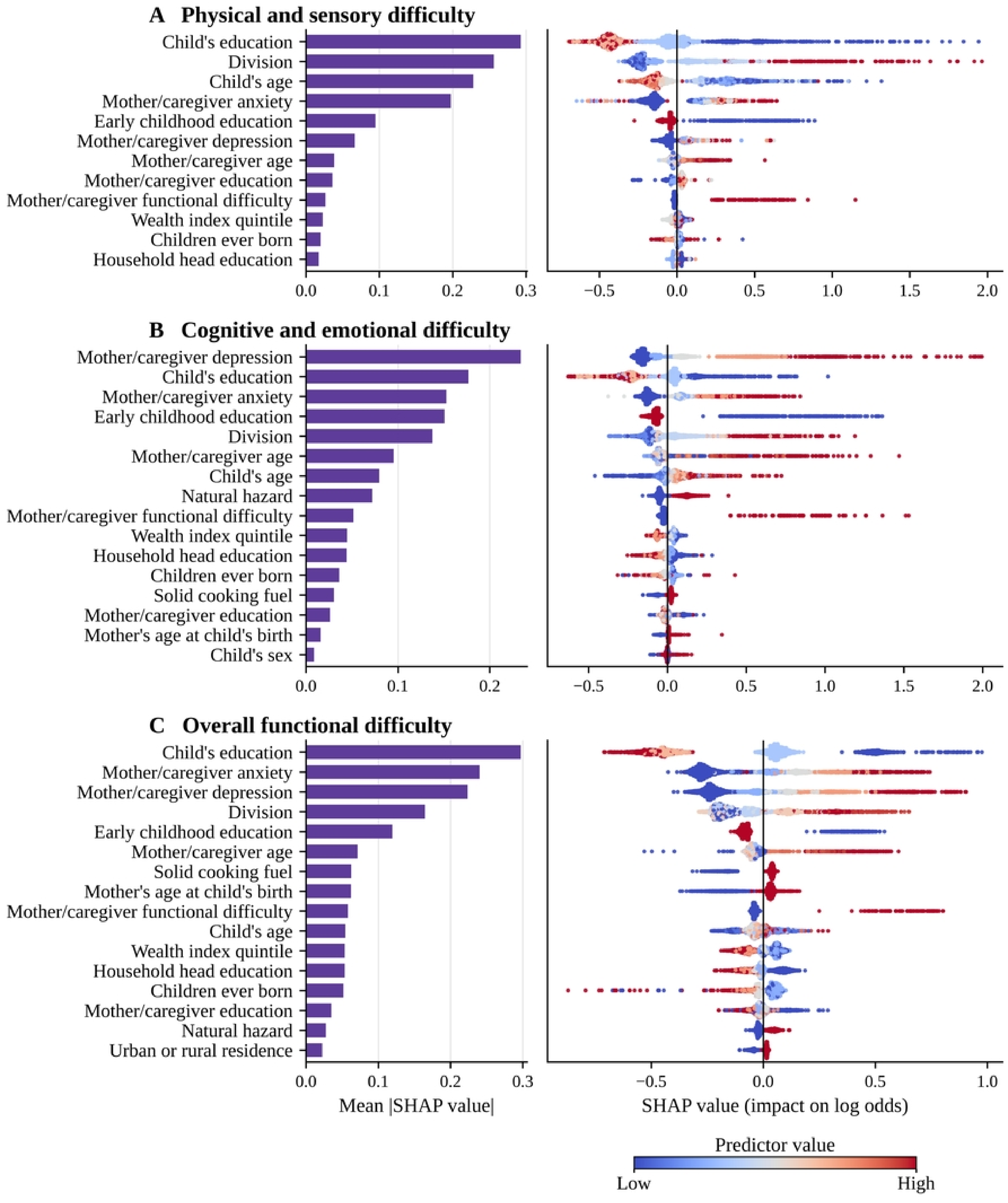
SHAP summary of the selected models for the three outcomes. Note: Left, mean absolute SHAP value of each predictor. Right, SHAP values of 2,500 test-set children, colored by predictor value. Points to the right of zero increase the predicted risk. Division is colored by its prevalence of the outcome. SHAP, SHapley Additive exPlanations.

### Robustness of the results

After recalibration, the observed-to-expected ratios of GB and CatBoost were 0.96 to 1.01, and the models gave a higher net benefit than screening all or no children at threshold probabilities from 1.5% to 25.5% (S6 Table and S2 Fig). AUCs were 0.719 or higher in every subgroup (S7 Table). In sensitivity analyses, grouped 10-fold cross-validation gave similar AUCs (0.809, 0.752 and 0.741), and other predictor sets, resampling or approaches to missing data changed the AUCs by 0.021 or less. SHAP rankings from other tree-based models agreed closely (rank correlations 0.84 or higher), and caregiver depression still ranked third when the child’s anxiety and depression were removed from the cognitive and emotional outcome (S8 Table).

## Discussion

This study used interpretable ML and MICS 2025 data to predict three forms of functional difficulty among children aged 5 to 17 years in Bangladesh and to identify their predictors. About one in eighteen children had functional difficulty, mostly cognitive or emotional. GB achieved AUCs of 0.85 for physical and sensory and 0.75 for cognitive and emotional difficulty, and CatBoost 0.74 for overall functional difficulty, with accuracies of 90% to 97%. Schooling, ECE, caregiver depression and anxiety, and division were the strongest predictors. The predominance of cognitive and emotional difficulty is consistent with the frequent co-occurrence of anxiety or depression and cognitive difficulty among Bangladeshi children [43], with evidence from 47 LMICs linking difficulties in accepting change, making friends, controlling behavior and remembering to poor mental well-being [44] and with factor analyses that separate the emotional items of the module [20,21]. Many affected children are therefore likely to need learning and psychosocial support rather than physical rehabilitation alone, a need that the overall indicator does not reveal.

The performance of GB and CatBoost compares well with that of other ML studies of national survey data in Bangladesh and other LMICs, which reported accuracies and AUCs of 80% and 0.761 for low birth weight [24], 69.5% and 0.734 for antenatal care use [25], 73% and 0.78 for early literacy and numeracy [22], and 66% and 0.71 for early childhood development in East Africa [45]. Our higher accuracies mainly reflect the low prevalence of functional difficulty, as illustrated by an accuracy of 97% but an AUC of only 0.62 for physical development in the Bangladeshi study [22]. Judged by the AUC, our models performed as well as or better than those of earlier studies. Values of 0.95 reported for learning difficulty [23] were obtained on resampled data and are not comparable, and resampling did not improve discrimination in our sensitivity analysis, in line with simulation studies [37,38].

The advantage of boosting over LR was clearest for physical and sensory difficulty, which suggests that interactions among predictors matter more for this outcome, whereas LR performed almost as well for the other two outcomes, as was also found for unmet need for family planning in Bangladesh [46]. Because recall was modest and precision low, the models are better suited to prioritising groups and areas for screening than to identifying individual children, a conclusion also reached for childhood anaemia in sub-Saharan Africa [47]. Their main public health value therefore lies in the predictors they reveal, all of which are collected routinely in household surveys and need no clinical assessment. SHAP showed transparently why a group is flagged as being at high risk, as in earlier Bangladeshi studies [22,24].

Among child factors, lower schooling and never attending ECE increased the predicted risk of all three outcomes. This agrees with analyses of the MICS 2019 in Bangladesh, in which children who had never attended an early childhood program had higher odds of functional difficulty [15] and educated children had fewer affected domains [14]. Similar patterns were reported in Nepal, where children with disabilities were less likely to attend school [9], and across 15 LMICs [48]. The association probably runs in both directions, because functional difficulty can keep children out of school and missed schooling can delay the recognition of difficulty. Older age lowered the predicted risk of physical and sensory difficulty but raised that of cognitive and emotional difficulty, which agrees with the widening of disability-related gaps in depression during adolescence across 44 LMICs [8].

Among caregiver factors, depression and anxiety were among the three strongest predictors of cognitive and emotional difficulty and of overall functional difficulty. To our knowledge, this has not been shown before for child functioning in Bangladesh, where depression affects about one in five women during pregnancy and more than one in four after childbirth [17]. The finding is consistent with Bangladeshi evidence that the mother’s own functional difficulty raises the odds of functional difficulty in her child [15,16]. The association may run in both directions, as parents of children with developmental disabilities report more depression than other parents [49]. It may also partly reflect shared reporting, but caregiver depression still ranked high when the child’s emotional domains were removed from the outcome. Caregiver mental health is therefore a modifiable target, and support for it may benefit both caregivers and children.

Among household factors, solid cooking fuel and exposure to natural hazards added to the prediction of cognitive and emotional difficulty. In Bangladesh, solid fuel use has been linked to delayed socio-emotional development among young children [18], adolescents exposed to floods had more anxiety and depression [19], mental health problems increased after other natural disasters [50] and flooding was linked to depression among pregnant women [51]. A similar association between solid fuel use and early child development was found in Ghana [52]. Our results extend this evidence to school-aged children. Both exposures also mark poverty and rural living and should not be read as causal, but they point to clean cooking and disaster preparedness as possible ways to protect children’s well-being. Division was among the five strongest predictors of every outcome. The highest prevalence in Sylhet and Mymensingh agrees with the MICS 2025 report [11] but not with the MICS 2019, in which Barishal had the highest odds [15]. Division probably captures differences in services, poverty and flood exposure that the other predictors did not fully measure, and its changing pattern needs further study before it guides the allocation of services.

### Strengths and limitations

This study has several strengths. It used recent nationally representative data, a validated instrument and domain-specific outcomes alongside the standard indicator. SHAP made the predictions transparent by showing how much each predictor contributed and in which direction. Performance was assessed with complementary measures, including accuracy, the AUC, calibration and decision curves, and the findings were consistent across sensitivity analyses. To our knowledge, no study has used ML to predict child functional difficulty in Bangladesh using the MICS 2025. The study also has limitations. First, the data were cross-sectional, so the associations cannot be interpreted as causal. Second, the module measures functional difficulty rather than clinical diagnoses. Third, recall and precision were low, largely because the outcomes were rare (weighted prevalence 2.3% to 5.7%).

## Conclusions and recommendations

Interpretable ML applied to routine national survey data can identify groups of children in Bangladesh at higher risk of functional difficulty, mainly those with limited schooling, no early childhood education and caregivers with poor mental health. Four practical steps follow, building on the Rights and Protection of Persons with Disabilities Act 2013 [13]. First, schools and ECE centers should add a short functional screening to routine school health checks, with priority to children who never attended ECE or are behind in school, and refer them to the government’s disability service centers. Second, community health workers could screen mothers and caregivers for depression and anxiety and offer psychological support, which reduced the prevalence of maternal depression compared with usual care (23% vs 53%) in a trial in rural Pakistan [53]. Third, disability and inclusive education services could provide learning support and mental health care alongside physical rehabilitation. Fourth, Sylhet, Mymensingh and households exposed to floods or solid fuel smoke should be prioritized in screening, disaster response and clean cooking programs. Future studies should validate these models in later MICS rounds and other South Asian countries and use longitudinal data to clarify the direction of the associations.

## Acknowledgments

The authors thank the Bangladesh Bureau of Statistics and UNICEF Bangladesh for conducting the MICS 2025 and the UNICEF MICS program for providing access to the data. The authors also thank Dr. Masudur Rahman Kanchon (Senior Research Associate, BRAC JPGSPH) and Tanjim Ahmed Ardi (Statistician, BRAC JPGSPH) for their guidance during this study.

## Declarations

### Author contributions

Conceptualization: Md. Rakib Akon, Md. Moyazzem Hossain.

Data curation: Md. Rakib Akon.

Formal analysis: Md. Rakib Akon.

Methodology: Md. Rakib Akon, Md. Moyazzem Hossain.

Software: Md. Rakib Akon.

Supervision: Md. Moyazzem Hossain.

Visualization: Md. Rakib Akon.

Validation: Md. Moyazzem Hossain, Md. Rakib Akon.

Writing original draft: Md. Rakib Akon.

Review and editing: Md. Moyazzem Hossain, Md. Rakib Akon.

### Data availability statement

This study is a secondary analysis of the Bangladesh MICS 2025 data set, and no new data were collected. The Bangladesh MICS 2025 data are owned by the Bangladesh Bureau of Statistics and UNICEF and are available free of charge from the UNICEF MICS website (https://mics.unicef.org/surveys) after registration.

### Competing interests

The authors have declared that no competing interests exist.

### Ethics statement

The MICS 2025 protocol was approved by the Ethical Review Committee of icddr,b in November 2024 (PR-24113), and informed consent was obtained from every respondent. This study is a secondary analysis of anonymized data obtained from the UNICEF MICS program, and no further ethical approval was required.

## Supporting information

**S1 Appendix. Machine learning algorithms, calibration, decision curves, sample size and SHAP.** (DOCX)

**S1 Table. Definitions and missing values of the candidate predictors.** (DOCX)

**S2 Table. Hyperparameters searched and selected.** (DOCX)

**S3 Table. Prevalence of functional difficulty by domain.** (DOCX)

**S4 Table. Performance of the ten models in the test set.** (DOCX)

**S5 Table. Cross-validated performance in the training set.** (DOCX)

**S6 Table. Calibration and comparison with logistic regression.** (DOCX)

**S7 Table. Performance of the selected models by subgroup.** (DOCX)

**S8 Table. Sensitivity analyses.** (DOCX)

**S9 Table. TRIPOD+AI checklist.** (DOCX)

**S1 Fig. Flow of children into the analysis.** (TIF)

S2 **Fig. Calibration and decision curves of the selected models.** (TIF)

## Notes

### Competing Interest Statement

The authors have declared no competing interest.

### Author Declarations

The original Bangladesh Multiple Indicator Cluster Survey (MICS) 2025 protocol was approved by the Ethical Review Committee of the International Centre for Diarrhoeal Disease Research, Bangladesh (icddr,b), Dhaka, Bangladesh, in November 2024 (reference PR-24113), and informed consent was obtained from all respondents during data collection. This study is a secondary analysis of anonymized data obtained from the UNICEF MICS program after registration. The authors had no access to information that could identify individual participants, and no additional ethical approval was required for this analysis.

## References

1. United Nations Children’s Fund (UNICEF). Seen, counted, included: using data to shed light on the well-being of children with disabilities. New York: UNICEF; 2021. Available: https://data.unicef.org/resources/children-with-disabilities-report-2021/

2. Fang Z, Cerna-Turoff I, Zhang C, Lu M, Lachman JM, Barlow J. Global estimates of violence against children with disabilities: An updated systematic review and meta-analysis. Lancet Child Adolesc Health. 2022;6: 313–323. doi:10.1016/s2352-4642(22)00033-5

3. Loeb M, Mont D, Cappa C, De Palma E, Madans J, Crialesi R. The development and testing of a module on child functioning for identifying children with disabilities on surveys. I: Background. Disabil Health J. 2018;11: 495–501. doi:10.1016/j.dhjo.2018.06.005

4. UNICEF, Washington Group on Disability Statistics. Module on child functioning. New York: UNICEF; 2021. Available: https://data.unicef.org/resources/module-on-child-functioning/

5. Olusanya BO, Kancherla V, Shaheen A, Ogbo FA, Davis AC. Global and regional prevalence of disabilities among children and adolescents: Analysis of findings from global health databases. Front Public Health. 2022;10: 977453. doi:10.3389/fpubh.2022.977453

6. Arpon EI, Naha SK, Mithu SH, Uddin J. Assessment of maternal age along with other risk factors for childhood disabilities: A cross-sectional study in thirty-eight countries. BMC Pediatr. 2025;25: 675. doi:10.1186/s12887-025-05991-0

7. Emerson E, Llewellyn G. The association between household wealth and the prevalence of child disability and specific functional limitations: Analysis of nationally representative cross-sectional surveys in 40 low- and middle-income countries. Disabil Health J. 2022;15: 101364. doi:10.1016/j.dhjo.2022.101364

8. Emerson E, Llewellyn G. Parental report of signs of anxiety and depression in children and adolescents with and without disability in middle- and low-income countries: meta-analysis of 44 nationally representative cross-sectional surveys. Child Psychiatry Hum Dev. 2025;56: 895–906. doi:10.1007/s10578-023-01608-8

9. Acharya P. Disability and educational outcomes in Nepal: Evidence from the 2019 Multiple Indicator Cluster Survey. PLOS Glob Public Health. 2026;6: e0006579. doi:10.1371/journal.pgph.0006579

10. Kamran Z, Kazi A. Association between harsh disciplinary methods and child functioning in children aged 7-14 years in Punjab, Pakistan. J Interpers Violence. 2024;39: 4549–4572. doi:10.1177/08862605241239449

11. Bangladesh Bureau of Statistics (BBS), UNICEF Bangladesh. Bangladesh Multiple Indicator Cluster Survey 2025, survey findings report. Dhaka: BBS; 2026. Available: https://www.unicef.org/bangladesh/en/reports/bangladesh-multiple-indicator-cluster-survey-2025-0

12. UNICEF Bangladesh. UNICEF concerned that more than half of children with disabilities in Bangladesh do not go to school [press release, 24 January]. Dhaka: UNICEF Bangladesh; 2023. Available: https://www.unicef.org/bangladesh/en/press-releases/unicef-concerned-more-half-children-disabilities-bangladesh-do-not-go-school

13. Government of the People’s Republic of Bangladesh. Rights and Protection of Persons with Disabilities Act, 2013. Dhaka: Bangladesh Parliament; 2013. Available: https://social.desa.un.org/sites/default/files/migrated/15/2019/11/Bangladesh_Rights-and-Protection-of-Persons-with-Disabilities-Act-2013.pdf

14. Habib MdJ, Hossain MdI, Haq I, Methun MdIH, Sakib MdS. Prevalence of child functional difficulties and its associated factors in Bangladesh: An application of count regression model. BioMed Res Int. 2022;2022: 6328522. doi:10.1155/2022/6328522

15. Anjum A, Ahammed T, Hasan MM, Chowdhury MAB, Uddin MdJ. Mother’s functional difficulty is affecting the child functioning: Findings from a nationally representative MICS 2019 cross-sectional survey in Bangladesh. Health Sci Rep. 2023;6: e1023. doi:10.1002/hsr2.1023

16. Yesmin MF, Chowdhury MRK, Bornee FA, Kader M, Mondal MNI, Hossain M, et al. Urban–rural difference in factors associated with childhood functional difficulty in Bangladesh: A cross-sectional study. Front Public Health. 2023;11: 1270853. doi:10.3389/fpubh.2023.1270853

17. Hoq MI, Hossain MM, Sayeed MA, Jakaria M. Trends in the prevalence of antenatal and postnatal depression in Bangladesh: A systematic review and meta-analysis. Heliyon. 2025;11: e41955. doi:10.1016/j.heliyon.2025.e41955

18. Rana J, Luna-Gutiérrez P, Haque SE, Nazif-Muñoz JI, Mitra DK, Oulhote Y. Associations between household air pollution and early child development among children aged 36–59 months in Bangladesh. J Epidemiol Community Health. 2022;76: 667–676. doi:10.1136/jech-2021-217554

19. Goldberg L, Luby S, Sayiara Shuchi N, Sen T, Hossen N, Wong-Parodi G, et al. Adolescent psychological health, temporal discounting, and climate distress under increased flood exposure in Bangladesh: A mixed-methods cross-sectional study. Lancet Planet Health. 2025;9: 101273. doi:10.1016/j.lanplh.2025.05.003

20. Zia N, Loeb M, Kajungu D, Galiwango E, Diener-West M, Wegener S, et al. Adaptation and validation of UNICEF/Washington Group child functioning module at the Iganga-Mayuge health and demographic surveillance site in Uganda. BMC Public Health. 2020;20: 1334. doi:10.1186/s12889-020-09455-1

21. Nolan E, Cost K, Miller R, Wang L, Yun-Ju C, Edwards J, et al. Adaptation and validation of the Washington Group/UNICEF child functioning module in a nationally representative sample of Canadian children and youth. BMC Public Health. 2025;25: 1954. doi:10.1186/s12889-025-23051-1

22. Islam F, Suhel GM, Afroz M, Apu MAI, Rana MJ, Hossain T, et al. Predicting child development across literacy, physical, learning, and social-emotional domains using supervised machine learning: A cross-sectional study based on MICS 2019 Bangladesh. Health Sci Rep. 2025;8: e71434. doi:10.1002/hsr2.71434

23. Mim MA, Khatun MR, Hossain MM, Rahman W, Munir A. Exploring early learning challenges in children utilizing statistical and explainable machine learning. Algorithms. 2025;18: 20. doi:10.3390/a18010020

24. Sultana N, Afia Z, Sifat IK, Zoha S, Jisa TA, Kibria MdK. Machine learning based prediction of low birth weight and its associated risk factors: Insights from the Bangladesh Demographic and Health Survey 2022. PLOS Glob Public Health. 2025;5: e0005187. doi:10.1371/journal.pgph.0005187

25. Salam MdA, Islam MdM, Karim MdR. Machine learning algorithms for predicting and identifying the influencing predictors of antenatal care visits among women in Bangladesh: Evidence from BDHS 2022 data. PLOS One. 2025;20: e0324226. doi:10.1371/journal.pone.0324226

26. Lundberg SM, Lee S-I. A unified approach to interpreting model predictions. 2017. pp. 4765–4774. Available: https://proceedings.neurips.cc/paper/2017/hash/8a20a8621978632d76c43dfd28b67767-Abstract.html

27. Washington Group on Disability Statistics. The Washington Group Short Set on Functioning – Enhanced (WG-SS Enhanced). Hyattsville, MD: Washington Group; 2020. Available: https://www.washingtongroup-disability.com/question-sets/wg-short-set-on-functioning-enhanced-wg-ss-enhanced/

28. Roberts DR, Bahn V, Ciuti S, Boyce MS, Elith J, Guillera-Arroita G, et al. Cross-validation strategies for data with temporal, spatial, hierarchical, or phylogenetic structure. Ecography. 2017;40: 913–929. doi:10.1111/ecog.02881

29. Collins GS, Ogundimu EO, Altman DG. Sample size considerations for the external validation of a multivariable prognostic model: a resampling study. Stat Med. 2016;35: 214–226. doi:10.1002/sim.6787

30. Kursa MB, Rudnicki WR. Feature selection with the Boruta package. J Stat Softw. 2010;36. doi:10.18637/jss.v036.i11

31. Breiman L. Random forests. Mach Learn. 2001;45: 5–32. doi:10.1023/a:1010933404324

32. Freund Y, Schapire RE. A decision-theoretic generalization of on-line learning and an application to boosting. J Comput Syst Sci. 1997;55: 119–139. doi:10.1006/jcss.1997.1504

33. Friedman JH. Greedy function approximation: A gradient boosting machine. Ann Stat. 2001;29: 1189–1232. doi:10.1214/aos/1013203451

34. Chen T, Guestrin C. XGBoost: A scalable tree boosting system. 2016. pp. 785–794. doi:10.1145/2939672.2939785

35. Prokhorenkova L, Gusev G, Vorobev A, Dorogush AV, Gulin A. CatBoost: unbiased boosting with categorical features. 2018. pp. 6638–6648. Available: https://proceedings.neurips.cc/paper/2018/hash/14491b756b3a51daac41c24863285549-Abstract.html

36. Lou Y, Caruana R, Gehrke J, Hooker G. Accurate intelligible models with pairwise interactions. 2013. pp. 623–631. doi:10.1145/2487575.2487579

37. van den Goorbergh R, van Smeden M, Timmerman D, Van Calster B. The harm of class imbalance corrections for risk prediction models: Illustration and simulation using logistic regression. J Am Med Inform Assoc. 2022;29: 1525–1534. doi:10.1093/jamia/ocac093

38. Carriero A, Luijken K, de Hond A, Moons KGM, van Calster B, van Smeden M. The harms of class imbalance corrections for machine learning based prediction models: A simulation study. Stat Med. 2025;44: e10320. doi:10.1002/sim.10320

39. Kapoor S, Narayanan A. Leakage and the reproducibility crisis in machine-learning-based science. Patterns. 2023;4: 100804. doi:10.1016/j.patter.2023.100804

40. Lundberg SM, Erion G, Chen H, DeGrave A, Prutkin JM, Nair B, et al. From local explanations to global understanding with explainable AI for trees. Nat Mach Intell. 2020;2: 56–67. doi:10.1038/s42256-019-0138-9

41. Riley RD, Ensor J, Snell KIE, Harrell FE, Martin GP, Reitsma JB, et al. Calculating the sample size required for developing a clinical prediction model. BMJ. 2020;368: m441. doi:10.1136/bmj.m441

42. Collins GS, Moons KGM, Dhiman P, Riley RD, Beam AL, Van Calster B, et al. TRIPOD+AI statement: Updated guidance for reporting clinical prediction models that use regression or machine learning methods. BMJ. 2024;385: e078378. doi:10.1136/bmj-2023-078378

43. Alam MI, Mansur M. Association of anxiety and depression with cognitive challenges in children in Bangladesh. PLOS One. 2026;21: e0343489. doi:10.1371/journal.pone.0343489

44. Chen S, Fernandez-Egea E, Rotenberg S, Cardinal RN, Machado DB, Smythe T, et al. Network analysis of functional disabilities and their association with mental well-being in children and adolescents: multi-country study across low- and middle-income countries. Br J Psychiatry. 2026;228: 116–125. doi:10.1192/bjp.2024.278

45. Tebeje TM, Tesfaye SH, Sisay G, Seboka BT, Tesfa GA, Sisay D, et al. Application of machine learning algorithms to predict early childhood development in children aged 24–59 months across three East African countries. PLOS One. 2025;20: e0332023. doi:10.1371/journal.pone.0332023

46. Alam MK, Rois R. Factors associated with the unmet need for spacing and limiting family planning: Evidence from a national survey. PLOS Glob Public Health. 2026;6: e0007412. doi:10.1371/journal.pgph.0007412

47. Gedefaw AE, Worku A, Mengistu AK, Terefe B, Taye EA, Kebede FB, et al. Explainable machine learning for predicting childhood anemia in Sub-Saharan Africa using population-based DHS Data (2016–2024). PLOS Glob Public Health. 2026;6: e0006999. doi:10.1371/journal.pgph.0006999

48. Mizunoya S, Mitra S, Yamasaki I. Disability and school attendance in 15 low- and middle-income countries. World Dev. 2018;104: 388–403. doi:10.1016/j.worlddev.2017.12.001

49. Scherer N, Verhey I, Kuper H. Depression and anxiety in parents of children with intellectual and developmental disabilities: A systematic review and meta-analysis. PLOS ONE. 2019;14: e0219888. doi:10.1371/journal.pone.0219888

50. Karim MdZ, Al-Mamun Md, Eva MA, Ali MdH, Kalam A, Uzzal NI, et al. Understanding mental health challenges and associated risk factors of post-natural disasters in Bangladesh: A systematic review. Front Psychol. 2024;15: 1466722. doi:10.3389/fpsyg.2024.1466722

51. Hanif S, Momo J-E-T, Jahan F, Goldberg L, Herbert N, Yeamin A, et al. Flooding and elevated prenatal depression in rural Bangladesh: A mixed methods study. PLOS Glob Public Health. 2025;5: e0004792. doi:10.1371/journal.pgph.0004792

52. Nazif-Muñoz JI, Spengler JD, Arku RE, Oulhote Y. Solid fuel use and early child development disparities in Ghana: Analyses by gender and urbanicity. J Expo Sci Environ Epidemiol. 2020;30: 698–706. doi:10.1038/s41370-020-0224-4

53. Rahman A, Malik A, Sikander S, Roberts C, Creed F. Cognitive behaviour therapy-based intervention by community health workers for mothers with depression and their infants in rural Pakistan: A cluster-randomised controlled trial. The Lancet. 2008;372: 902–909. doi:10.1016/s0140-6736(08)61400-2

